# Nationwide metagenomic characterization of shared and catchment-specific wastewater resistomes in Sweden

**DOI:** 10.64898/2026.12.09.26370027

**Authors:** Mariano A. Molina, Milan S. Stosic, Anna J. Székely, Jiayao Lei, Laila Sara Arroyo Mühr

## Abstract

Antimicrobial resistance (AMR) surveillance is largely centered on clinical isolates and therefore captures only a fraction of the resistance determinants circulating at the population level. Wastewater metagenomics offers a complementary approach by integrating antimicrobial resistance genes (ARGs) across entire sewer catchments. Here, we performed a nationwide cross-sectional shotgun metagenomic survey of influent wastewater from 16 wastewater treatment plants (WWTPs) distributed across Sweden to define shared and locally variable components of the wastewater resistome, assess geographic structuring, examine catchment-level correlates, and characterize single-nucleotide polymorphism (SNP)-confirmed resistance determinants. Across all sites, 1,561 ARG accessions were detected, with 205 present in all 16 catchments, defining a shared spatial core during the sampling period. Although resistome composition varied between WWTPs, differences between sites were not associated with geographic distance. After accounting for sequencing depth, a tenfold increase in population served was associated with approximately 90 additional ARG accessions (95% CI, 14–166). Municipality-level foreign-born population percentage was associated with resistome composition after adjustment for sequencing depth and population served, uniquely accounting for 11.3% of total variation (*q* = 0.0195). Regional antibiotic dispensing was not significantly associated with matching resistance-class ARG abundance. Variant-level analysis further identified 77 distinct SNP-confirmed resistance accessions. Clinically prioritized resistance classes differed in prevalence architecture, with tetracycline and sulfonamide resistance showing the largest core fractions. Altogether, these findings reveal a shared national wastewater resistome alongside catchment-level variation and establish a population-level baseline for wastewater-based AMR surveillance in Sweden.

## 1. Introduction

Antimicrobial resistance (AMR) is sustained by the circulation of resistance determinants across interconnected human, animal, and environmental reservoirs, yet surveillance remains predominantly centered on resistant organisms recovered from clinical infections (Berendonk et al., 2015). Although indispensable for patient care and healthcare surveillance, clinical data provide an incomplete view of resistance circulating in the wider population, including asymptomatic carriage and resistance determinants that have not yet emerged in clinically sampled pathogens. Municipal wastewater offers a complementary population-level perspective by aggregating biological material from large human populations within defined sewer catchments, thereby providing an opportunity to monitor the broader reservoir from which clinically relevant resistance may emerge or disseminate (Hendriksen et al., 2019; Munk et al., 2022). The expansion of wastewater surveillance during and following the COVID-19 pandemic has further increased interest in incorporating AMR into wastewater-based public health surveillance strategies (Davis et al., 2025). This interest is reinforced by the recast EU Urban Wastewater Treatment Directive, which requires AMR monitoring in urban wastewater from agglomerations of at least 100,000 population equivalents (European Parliament and Council of the European Union, 2024). Recent studies nevertheless highlight that translation of environmental resistome data into interpretable and standardized surveillance information remains at an early stage (Chau et al., 2022; Hughes et al., 2026).

Shotgun metagenomic sequencing is particularly suited to this purpose because it enables untargeted characterization of hundreds to thousands of antimicrobial resistance genes (ARGs) within complex microbial communities (Davis et al., 2025). Large-scale studies have demonstrated that urban sewage resistomes vary substantially across countries and global regions, reflecting combinations of antimicrobial use, sanitation, socioeconomic conditions, microbial ecology, and other population-level factors (Hendriksen et al., 2019; Munk et al., 2022). Within-country analyses of population demographics and antibiotic use may help clarify whether these factors also correspond to differences among catchment resistomes (Persson et al., 2026). A metagenomic survey of 757 sewage samples from 243 cities in 101 countries, for example, revealed pronounced global differences in ARG composition and diversity (Munk et al., 2022). Notably, the latest national-scale studies have begun to resolve variation within countries: wastewater metagenomics can discriminate resistomes among catchments, complement targeted molecular surveillance, and identify associations between influent resistome characteristics and population size or density (Knight et al., 2025; Knight et al., 2024). At finer spatial scales, city-wide and genome-resolved studies have revealed strong source-specific resistome signatures and heterogeneous distributions of ARGs and their microbial hosts (Xu et al., 2026).

An emerging question is therefore not simply which ARGs are present in wastewater, but how the population-level resistome is organized across space. Resistance determinants repeatedly detected across geographically separated wastewater treatment systems may constitute a shared or core resistome (Zhu et al., 2025). Recent nationwide wastewater analyses have shown that core and rarer resistome fractions can differ strikingly in abundance, diversity, plasmid association, and potential clinical relevance (Wang et al., 2025). However, the extent to which within-country resistome heterogeneity reflects geographic separation itself, instead of characteristics of individual catchments, remains poorly resolved (Martiny et al., 2025). This distinction is important for surveillance design, as geographic structuring and catchment-specific variation may inform the selection of sites for national monitoring. A second analytical challenge concerns resistance mechanisms that depend on specific nucleotide substitutions. Sequence homology alone does not establish resistance for these loci, and variant-level confirmation is required to distinguish resistance-associated alleles from susceptible homologues (Forde et al., 2022). The current AMR++/MEGARes bioinformatic pipeline permits such resistance-conferring variants to be verified directly from metagenomic reads, improving the specificity with which mutation-dependent resistance can be interpreted (Bonin et al., 2023).

Sweden provides an informative setting in which to address these questions. The country has established clinical AMR surveillance and comparatively low antimicrobial consumption and clinical resistance levels in a European context, yet the population-level wastewater resistome remains incompletely characterized (Bruyndonckx et al., 2021; McDonnell et al., 2017). Swedish studies have demonstrated ARGs in wastewater-impacted aquatic environments and receiving waters using targeted molecular approaches and metagenomics, including spatial differences in Swedish recipient waters and along the Göta Älv river system, as well as increased ARG concentrations downstream of a WWTP in the Stångån River (Berglund et al., 2015; Gómez-Martínez et al., 2026; Lai et al., 2021). However, these studies have primarily focused on individual regions, treatment systems, effluents, or receiving environments. Using the same national wastewater sampling strategy, we previously observed pronounced catchment-specific structuring of the wastewater microbial community (Mukhedkar et al., 2026), raising the question of whether resistance determinants reproduce these local microbial signatures or instead form a more widely shared national background.

Here, we used shotgun metagenomic sequencing and the AMR++/MEGARes pipeline to characterize the influent wastewater resistome across 16 WWTP catchments distributed throughout Sweden. We aimed to define the nationally shared and locally variable components of the resistome, determine whether between-catchment compositional differences followed geographic distance, evaluate associations of resistome features with catchment characteristics, demographic composition, and regional antibiotic dispensing, and characterize clinically prioritized resistance determinants, including SNP-confirmed mutation-dependent loci. Our study provides a cross-sectional population-level baseline for wastewater AMR surveillance in a low-resistance setting and a framework for distinguishing shared background resistance from catchment-specific signals.

## 2. Material and methods

### 2.1. Sampling strategy and study design

This study included influent wastewater samples collected in May 2024 from 16 WWTPs distributed across Sweden. The participating sites were Gävle (Duvbackens avloppsreningsverk), Göteborg (Ryaverket), Kalmar (Kalmarsundsverket), Karlstad (Sjöstadsverket), Linköping (Nykvarnsverket), Luleå (Uddebo reningsverk), Malmö (Sjölunda reningsverk), Umeå (Öns reningsverk), Uppsala (Kungsängsverket), Västerås (Kungsängsverket), Östersund (Gövikens reningsverk), Östhammar (Alunda avloppsreningsverk), and four WWTPs in the Stockholm region: Bromma (Bromma reningsverk), Grödinge (Himmerfjärdsverket), Henriksdal (Henriksdals reningsverk), and Käppala (Käppalaverket).

Influent wastewater was collected according to standardized local procedures. At most WWTPs, untreated wastewater representative of a single sampling day was obtained using flow-compensated sampling. Uppsala differed from the other sites in that daily samples were combined in proportion to flow to generate a weekly composite sample for analysis. Samples were transported under cooled conditions to the analytical laboratory, and nucleic acid extraction was performed within 60 h of completion of sample collection.

### 2.2. Nucleic acid extraction and shotgun metagenomic sequencing

Total nucleic acids were extracted from 40 mL of influent wastewater using the Maxwell® RSC Enviro TNA Kit on the Maxwell® RSC instrument (Promega Corporation, Madison, WI, USA), using the PureFood GMO and Authentication program and following the manufacturer’s recommendations, as previously described (Isaksson et al., 2022). Total genomic DNA concentrations were measured using the Quant-iT™ PicoGreen™ dsDNA Assay Kit (Thermo Fisher Scientific, Waltham, MA, USA). Shotgun metagenomic libraries were prepared using the Illumina DNA Prep Tagmentation kit with dual indices according to the manufacturer’s instructions. Sequencing was performed on an Illumina NovaSeq 6000 S4 platform using paired-end 2 × 150 bp sequencing. Following quality trimming, the median sequence output was 32.2 Gb per sample.

### 2.3. ARG detection and filtering

Adapter removal and quality trimming were performed using Trimmomatic, applying a minimum read length of 36 bp and a sliding-window filter of 4:15 (Bolger et al., 2014). The resulting quality-trimmed paired-end reads were used as input for resistome analysis. AMR profiles were characterized using AMR++ v4, a Nextflow-based bioinformatics workflow for shotgun metagenomic AMR analysis, together with the MEGARes AMR database (Bonin et al., 2023). The MEGARes reference database used for the analysis was downloaded on August 15, 2026. Quality-trimmed reads were aligned against the MEGARes reference database, and resistance determinants were quantified at the gene level using fragment-based counting.

To define filtering parameters for the primary resistome analysis, we performed an AMR++ threshold sweep across five minimum gene-fraction (GF; 0-0.80) and seven minimum query-coverage (QC; 0-0.95) settings. QC = 0.50 produced the largest reduction in low-support/partial-mapping signal, with relatively little additional change at higher QC thresholds, whereas GF = 0.25 substantially reduced the number of detected accessions while preserving most resistance-class diversity. Based on this balance, QC = 0.50 and GF = 0.25 were selected for the primary analysis (**Supplementary Figs. S1-S3**; **Supplementary Table S2**). Robustness of the main findings was additionally assessed using QC = 0.50 and GF = 0.10 as a sensitivity analysis. For mutation-dependent resistance determinants, AMR++ SNP verification was enabled, and loci requiring resistance-associated substitutions were considered confirmed only when the corresponding SNP was detected. SNP coverage statistics were retained for variant-level analyses.

### 2.4. Sequencing depth and wastewater metadata

For downstream statistical analyses, AMR count data were considered together with sample-specific sequencing depth. Sequencing depth was defined as the number of post-trimming paired-end fragments, estimated from the number of sequences in the corresponding R1 FASTQ file for each sample. Wastewater metadata were compiled for each WWTP and included sampling date, geographical location, population served, wastewater flow, and pepper mild mottle virus (PMMoV) concentration expressed as copies per litre. PMMoV copy numbers were determined using the primers described previously (Zhang et al., 2005), following the method detailed by Persson *et al*. (Persson et al., 2026). Total daily PMMoV load was calculated as concentration multiplied by wastewater flow and expressed as copies per day. Per-capita PMMoV loads are provided in **Supplementary Table S1**, whereas total daily loads were used in the figures and association analyses. Sequencing depth was included to account for differences in metagenomic library size between samples, while population served, wastewater flow, and total daily PMMoV load were evaluated as potential explanatory variables in downstream statistical analyses.

### 2.5. Resistome profiling and prevalence analysis

Gene-level AMR++ output generated using the primary filtering thresholds was used for downstream resistome profiling. The primary antibiotic resistome included determinants annotated as drug resistance and multi-compound determinants explicitly including drug resistance; determinants conferring only biocide and/or metal resistance were excluded from ARG-specific analyses. ARG abundance was normalized to counts per million post-trimming sequenced fragments (CPM), ARG richness was defined as the number of detected MEGARes accessions per sample, and Shannon diversity was calculated from ARG relative abundances. ARGs were classified by prevalence across the 16 WWTPs as core (16/16), near-core (14–15/16), common (8–13/16), or local/variable (1–7/16). Core and non-core abundance were calculated by summing CPM within each group, and core share was expressed as the percentage of total ARG abundance attributable to core accessions. Core membership was additionally evaluated at GF = 0.10 with QC fixed at 0.50, and overlap between the two core sets was quantified using Jaccard similarity. For non-core ARGs detected in 4–15 WWTPs, site concentration was defined as the maximum proportion of summed CPM across the sampled WWTPs contributed by a single site.

For MEGARes accessions requiring variant confirmation, AMR++ evaluated aligned reads for the annotated resistance-associated variants. The resulting SNP-confirmed count matrix was used for the primary resistome analyses. No additional SNP-position coverage or supporting-read threshold was applied during downstream processing. Reported SNP read-count ratios were calculated by dividing the reported SNP-confirming read count by the reported SNP-position covering-read count. For the gene-family overview, prevalence was defined as the number of WWTPs with at least one confirmed accession in each family, and distinct confirmed accessions were counted nationally and per site. Representative profiles were generated for one accession from each of the GYRA, MLS23S, RPOB, and TET16S families, selected by highest confirmed-site prevalence followed by highest summed SNP-confirming read count. Clinically prioritized resistance analyses included beta-lactam, aminoglycoside, fluoroquinolone, glycopeptide, macrolide–lincosamide–streptogramin, sulfonamide, trimethoprim, tetracycline, phenicol, oxazolidinone, lipopeptide, and fosfomycin resistance; SNP-confirmed mutation-dependent accessions were also summarized separately.

### 2.6. Compositional and spatial resistome analysis

Between-sample differences in resistome composition were evaluated using centered log-ratio (CLR) transformation of the sample-by-ARG count matrix. A pseudocount of 0.5 was added to all ARG counts before transformation to accommodate zero values. CLR values were calculated within each sample as the natural logarithm of each pseudocount-adjusted count minus the mean logarithm across all ARG accessions in that sample. Principal component analysis (PCA) was performed on the CLR-transformed matrix without variance scaling, and the ten accessions contributing most strongly to each of the first two principal components were identified from their absolute loadings (**Supplementary Fig. S5**). Pairwise Aitchison distances were calculated as Euclidean distances between CLR-transformed profiles, and geographic distances between WWTPs were calculated from site coordinates using the Haversine formula. Comparisons included the 120 unique WWTP pairs, with distances among the four Stockholm-region WWTPs additionally examined separately (**Fig. 3**). For visualization of broader similarity structure, an undirected network retained the 15% of WWTP pairs with the smallest Aitchison distances. Node positions were generated using the Fruchterman–Reingold force-directed algorithm, with inverse Aitchison distance used as the edge weight (**Supplementary Fig. S6**).

### 2.7. Demographic characteristics and antibiotic dispensing data

Municipality-level demographic data were obtained from Persson *et al*. (2026). Variables included foreign-born population percentage, the proportion of residents aged ≥70, and a socioeconomic index. The socioeconomic index was calculated as the mean of the percentages of inhabitants with only pre-secondary education, with a low economic standard, and receiving economic assistance or experiencing long-term unemployment. Higher values indicate greater socioeconomic vulnerability. Demographic characteristics were assigned to WWTPs using the municipality or contributing municipalities, with population-weighted estimates for Stockholm-area catchments (**Supplementary Table S6**).

Regional antibiotic dispensing data were obtained from the Swedish National Board of Health and Welfare (Socialstyrelsen) Statistical Database for Pharmaceuticals (Socialstyrelsen, 2026). Monthly pharmacy dispensations per 1,000 inhabitants were extracted for both sexes and all ages and averaged over February–April 2024, preceding wastewater sampling in May 2024. Antibiotic classes comprised tetracyclines (ATC J01A), beta-lactams (J01C and J01D), sulfonamides/trimethoprim (J01E), macrolides–lincosamides–streptogramins (J01F), and fluoroquinolones (J01MA). Dispensations were summed within each class without double-counting parent categories and constituent substances. Each WWTP was assigned the estimate for its corresponding region, yielding 12 regional exposure estimates across 16 sites. These estimates were matched to wastewater ARG abundance by resistance class, expressed as summed class-specific CPM. The dispensing data cover prescribed medicines dispensed at pharmacies and exclude drugs administered directly in hospitals.

### 2.8. Statistical analysis

Statistical analyses and visualization were performed in R v4.3.3. Associations were assessed using Spearman correlations, with partial correlations controlling for sequencing depth. Geographic and Aitchison distances were compared using Spearman correlation with 9,999 permutations of sample identities to account for dependence among pairwise distances. Linear models evaluated ARG richness against log_10_ population served, wastewater flow, or daily PMMoV load separately, adjusting for log_10_ sequencing depth. Adjusted richness and PC2 plots showed observations and fitted means at median log10 sequencing depth. Population–richness sensitivity analyses used GF = 0.10 and excluded the smallest and/or largest catchments. Additional population models evaluated log10 core and non-core CPM and core abundance share.

Demographic predictors were tested separately against richness, Shannon diversity, and log10 total ARG CPM, adjusting for log10 sequencing depth and log10 population served. Percentage-based predictors were expressed per 10-percentage-point increase. Composition was assessed using partial RDA with the same covariates and 9,999 reduced-model residual permutations; unique R^2^ referred to total CLR-transformed variation. Sensitivity analyses excluded individual sites or all Stockholm-area WWTPs while retaining the original CLR transformation. Antibiotic models related log10 matching-class ARG CPM to regional dispensing, adjusting for log10 sequencing depth, with region-clustered CR2 standard errors and Satterthwaite inference. Benjamini–Hochberg correction was applied separately across 15 partial correlations, three catchment-proxy models, three core/non-core models, nine demographic outcome tests, three demographic composition tests, and five antibiotic-class models. Sensitivity *p*-values were unadjusted. Correlation and regression tests were two-sided; RDA tests used upper-tail pseudo-F statistics. Significance was defined as *q* < 0.05 for corrected analyses and *p* < 0.05 otherwise.

## 3. Results

### 3.1. Nationwide wastewater sampling and resistome diversity

The study included influent wastewater samples from 16 WWTPs across Sweden, including four sites in the Stockholm region (**Fig. 1A**). Populations served ranged from approximately 4,500 to 875,000 inhabitants, with substantial variation in wastewater flow and total daily PMMoV load across sites (**Fig. 1B**; **Supplementary Table S1**); all samples were positive for PMMoV. Sequencing depth also varied across samples (**Supplementary Table S1**). Following a systematic AMR++ threshold assessment across 35 query-coverage (QC)/gene-fraction (GF) combinations, QC = 0.50 and GF = 0.25 were selected for the primary resistome analyses, as these settings reduced partial-mapping signals and the number of detected accessions while preserving most resistance-class diversity (**Supplementary Figs. S1–S3**; **Supplementary Table S2**). Across all sites, 1,561 ARG accessions were detected, with a mean richness of 650 accessions per WWTP (range, 459–816) and variation in both ARG richness and Shannon diversity (**Fig. 1C**). ARG richness was highest in Stockholm–Käppala, Linköping, and Stockholm–Henriksdal, and lowest in Umeå, Kalmar, and Karlstad. Despite these differences, resistance-class composition was broadly similar across sites, with tetracycline, macrolide–lincosamide–streptogramin (MLS), beta-lactam, and aminoglycoside resistance determinants comprising substantial fractions of the resistome (**Fig. 1D**).

**Figure 1.**
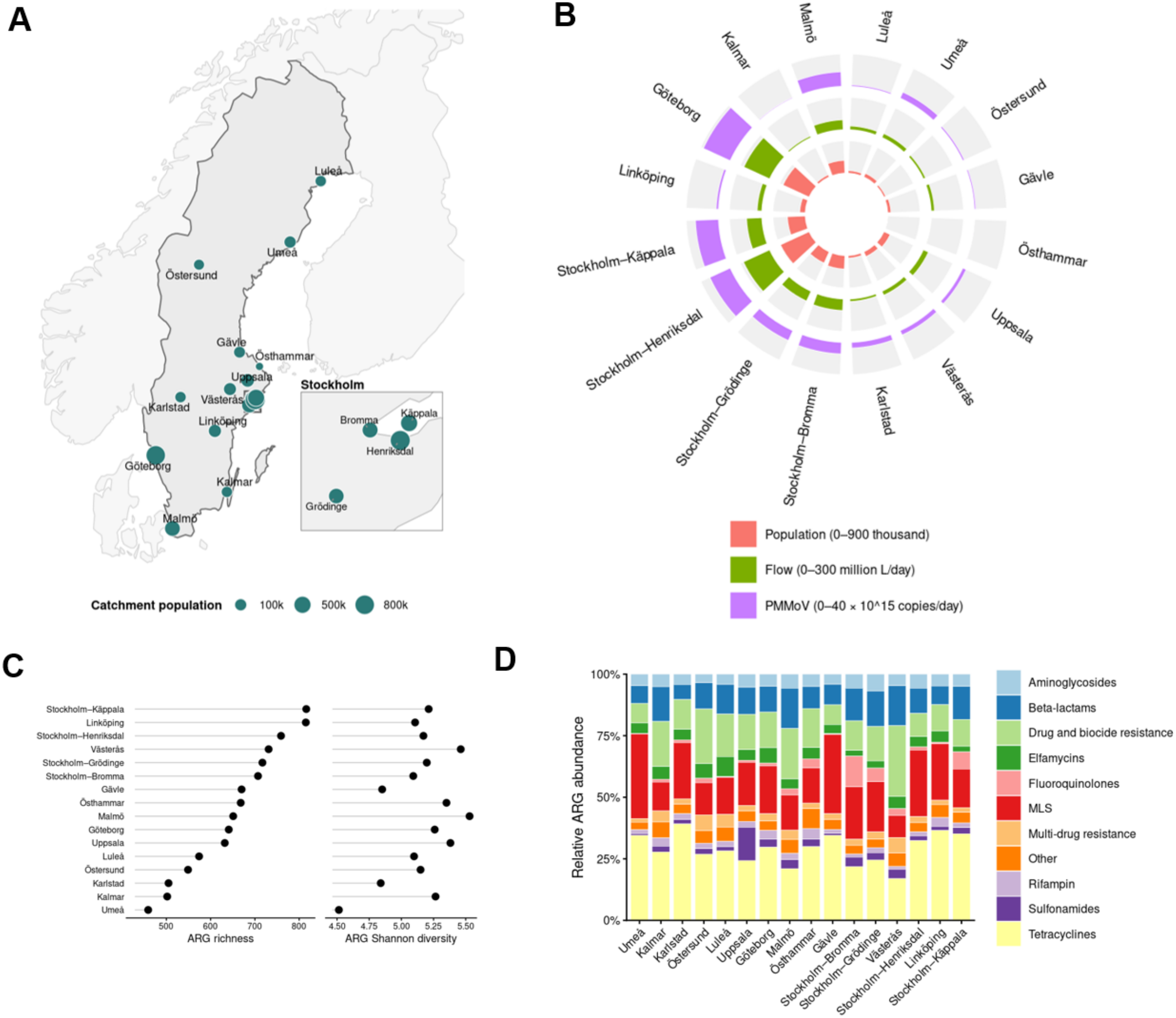
Nationwide overview of wastewater sampling sites and ARG profiles across Sweden. (**A**) Geographic distribution of the 16 wastewater treatment plants (WWTPs). Point size represents population served; the four Stockholm-area WWTPs are shown in the inset. (**B**) Circular overview of population served, wastewater flow, and total daily pepper mild mottle virus (PMMoV) load, shown from the inner to the outer track. PMMoV load was calculated as concentration (copies/L) multiplied by wastewater flow (L/day). Each track uses an independent scale starting at zero, with its maximum indicated in the legend. (**C**) ARG accession richness and Shannon diversity across WWTPs, ordered by increasing richness from bottom to top. (**D**) Relative ARG abundance by resistance class across WWTPs, ordered by increasing ARG richness from left to right. The ten most abundant classes are shown individually, with remaining classes grouped as “Other.” MLS, macrolide–lincosamide–streptogramin resistance.

### 3.2. A shared spatial core resistome coexists with substantial site-level variation

ARG prevalence varied widely across the 16 WWTPs, ranging from determinants detected at a single site to 205 ARG accessions detected in all 16 WWTPs and classified as the spatial core resistome for the sampling period (**Fig. 2A**; **Supplementary Fig. S4**). These core accessions represented 13.1% of all detected ARG accessions but accounted for 62.5–79.4% of total ARG abundance within individual WWTPs. Core and near-core ARGs generally showed higher mean abundance than less prevalent determinants, whereas the local/variable fraction consisted predominantly of lower-abundance ARGs. At the less stringent GF threshold of 0.10, 336 accessions were classified as core, including all 205 core accessions identified at the primary threshold (**Supplementary Table S3**). ARG accessions with the highest variance in log_10_-transformed abundance across the 16 WWTPs showed distinct site-level abundance profiles (**Fig. 2B**). Among non-core ARGs detected in 4–15 WWTPs, a subset was strongly concentrated at individual sites, in some cases with more than half of their summed CPM across the sampled WWTPs contributed by a single catchment (**Fig. 2C**). Prevalence architecture also differed by resistance class, with some classes containing larger proportions of core or near-core determinants and others dominated by common or local/variable ARGs (**Fig. 2D**).

**Figure 2.**
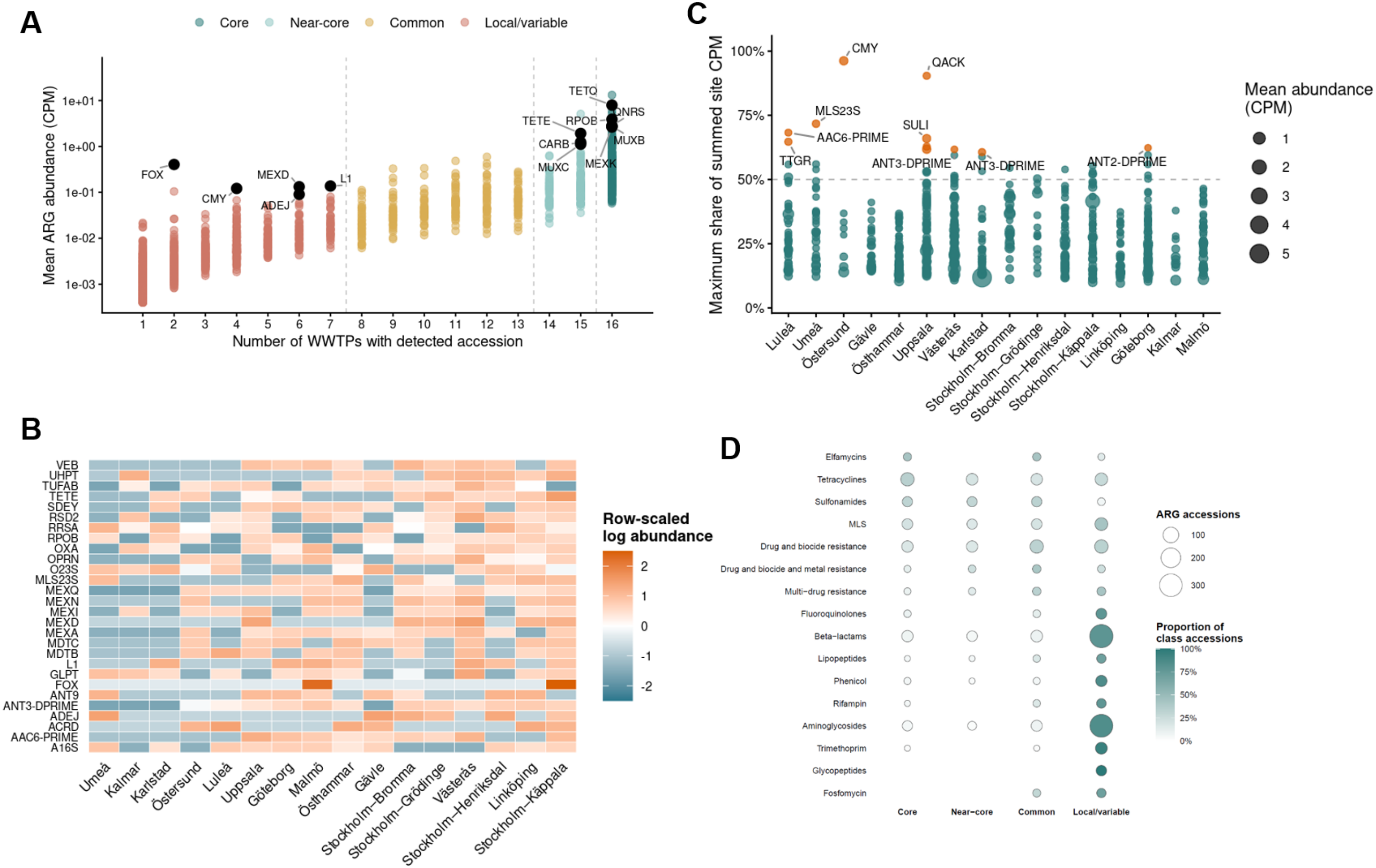
Prevalence, variability, and resistance-class architecture of the Swedish wastewater resistome. (**A**) Prevalence–abundance distribution of ARG accessions across the 16 wastewater treatment plants (WWTPs). Accessions were classified as core (16/16 WWTPs), near-core (14–15/16), common (8–13/16), or local/variable (1–7/16). Mean abundance across all 16 sites is expressed as counts per million sequenced fragments (CPM) on a logarithmic scale. Selected accessions are highlighted in black and labelled by gene family. (**B**) Heatmap of highly variable ARG accessions across WWTPs. Colors represent row-standardized log-transformed CPM, highlighting differences in each accession’s abundance across sites. Rows are labelled by gene family, and sites are ordered by increasing ARG richness. (**C**) Site concentration of non-core ARG accessions detected in 4–15 WWTPs. Each accession is assigned to the WWTP contributing the largest share of its summed CPM across the 16 sites. Point size represents mean CPM; orange points indicate a maximum site contribution of at least 60%, with selected accessions labelled. The dashed line marks a 50% contribution. (**D**) Distribution of prevalence categories within resistance classes. Point size represents the number of ARG accessions in each class and prevalence category; shading represents their proportion of all detected accessions within that class. MLS, macrolide–lincosamide–streptogramin resistance.

### 3.3. Between-site variation in wastewater resistome composition

Aitchison PCA showed variation in ARG composition across WWTPs, with the first two principal components explaining 18.8% and 10.9% of the total variance, respectively (**Fig. 3A**). The ARG accessions contributing most strongly to PC1 and PC2 are shown in **Supplementary Fig. S5**. Pairwise geographic distance was not significantly associated with Aitchison resistome distance (Spearman ρ = −0.09, permutation *p* = 0.55; **Fig. 3B**). Across all 120 WWTP pairs, Aitchison distances ranged from 38.2 to 63.0 (median, 46.9), compared with 39.0–49.6 (median, 47.8) among the four Stockholm-region WWTPs (**Fig. 3B–C**). The similarity network linked WWTP pairs with the smallest Aitchison distances (lowest 15%). These links included geographically distant sites, such as Umeå and Karlstad, while the Stockholm-region WWTPs did not form a single cluster (**Supplementary Fig. S6**).

### 3.4. Catchment characteristics and demographic correlates of the wastewater resistome

ARG richness was positively associated with sequencing depth (Spearman ρ = 0.58, *p* = 0.0179; **Supplementary Fig. S7**). After adjustment for sequencing depth, a tenfold increase in population served was associated with approximately 90 additional ARG accessions (β = 89.9, 95% CI, 13.6–166.2; *q* = 0.0452; **Fig. 4A**). The population–richness association remained positive across filtering and catchment-exclusion analyses, although it was no longer statistically significant after excluding the largest catchment (*p* = 0.0579; **Supplementary Tables S3** and **S4**). Associations with core and non-core abundance did not remain significant after FDR correction (**Supplementary Table S5**). Depth-adjusted correlations also linked population served, wastewater flow, and daily PMMoV load to ARG richness and PC2 scores (**Supplementary Figs. S8–S9**).

**Figure 3.**
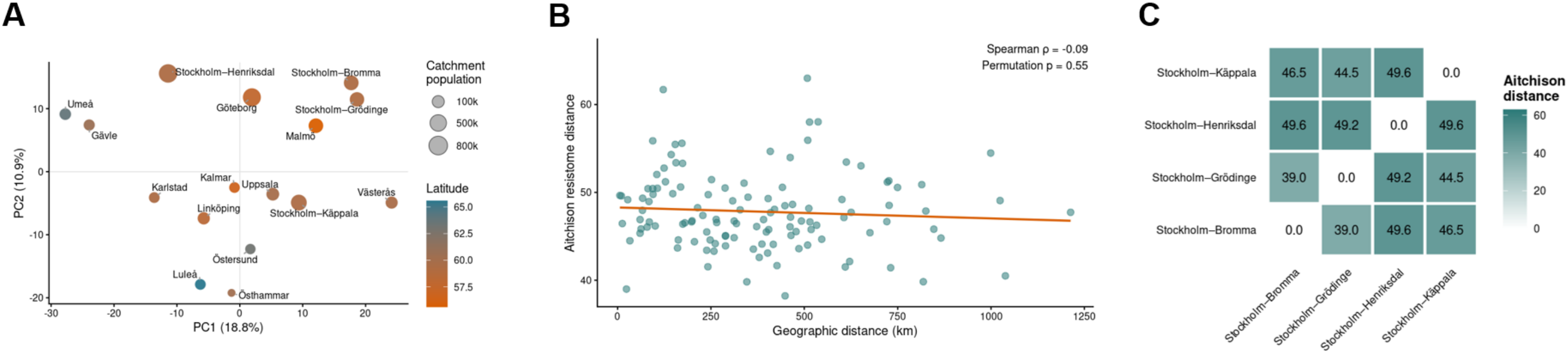
Geographic patterns of wastewater resistome composition across Swedish WWTPs. (**A**) Principal component analysis (PCA) of centered log-ratio (CLR)-transformed ARG count profiles from the 16 WWTPs, following addition of a pseudocount of 0.5. Point size represents population served, and color indicates latitude. Axis labels show the percentage of total variance explained. (**B**) Relationship between geographic distance and Aitchison resistome distance for the 120 unique WWTP pairs. Aitchison distances were calculated as Euclidean distances between CLR-transformed profiles. Spearman’s ρ is shown with a two-sided *p*-value calculated using 9,999 permutations of sample identities, preserving the dependence among pairwise distances. The fitted linear trend is shown for visualization. (**C**) Pairwise Aitchison distances among the four Stockholm-region WWTPs. Cell values indicate distances.

**Figure 4.**
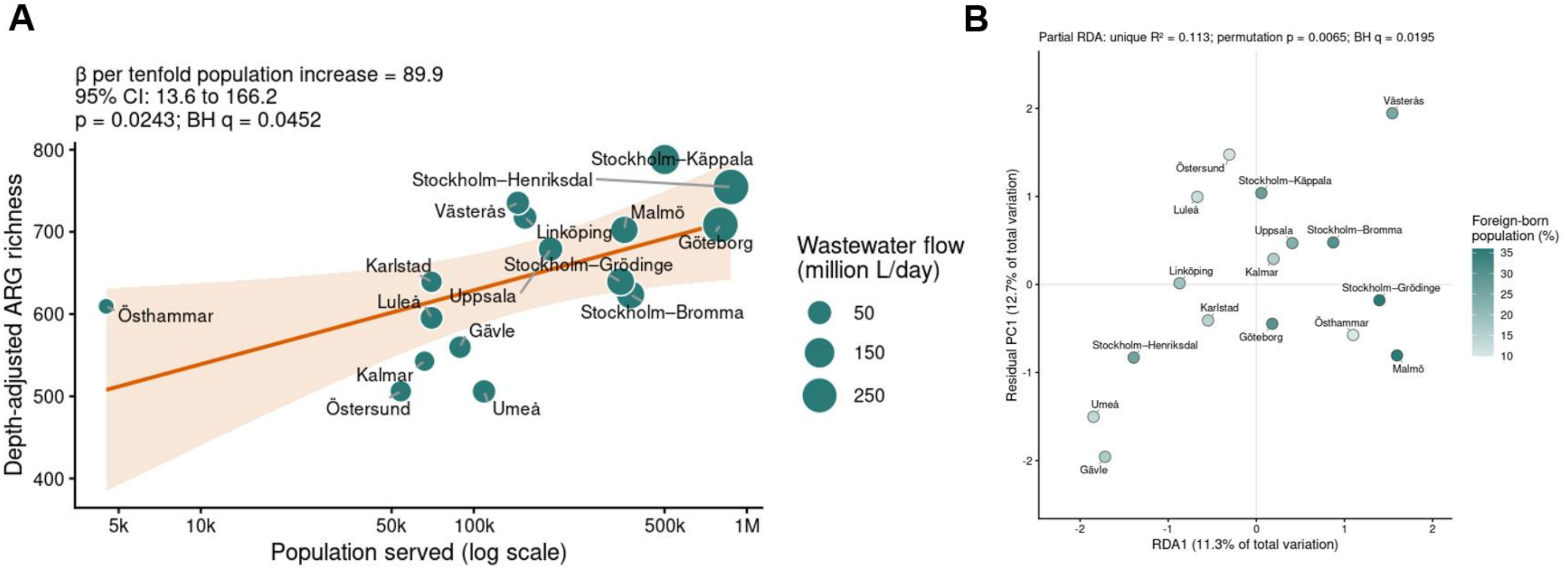
Associations of population served and demographic characteristics with wastewater resistome features. (**A**) Association between population served and ARG accession richness across the 16 WWTPs, adjusted for sequencing depth using a linear model containing log10 sequencing depth and log10 population served. Points show richness adjusted to the median log10 sequencing depth; point size represents wastewater flow. The line and shaded band show the fitted mean and its 95% confidence interval at that reference depth. Population served is displayed on a logarithmic axis. The coefficient (β) represents the change in richness per tenfold increase in population served. The *p*-value and FDR-adjusted *q*-value are shown, with correction across the three population, flow, and PMMoV proxy models. (**B**) Partial redundancy analysis (RDA) of CLR-transformed ARG profiles in relation to municipality-level foreign-born population percentage, conditioning on log_10_ sequencing depth and log_10_ population served. Color indicates foreign-born population percentage. RDA1 represents the constrained demographic axis, and residual PC1 represents the first unconstrained axis; axis percentages refer to total CLR-transformed variation. The unique R², *p*-value from 9,999 reduced-model residual permutations, and FDR *q*-value across the three demographic composition tests are shown.

Among the demographic characteristics examined (**Supplementary Table S6**), foreign-born population percentage was associated with resistome composition after adjustment for sequencing depth and population served, uniquely accounting for 11.3% of total variation (pseudo-F = 1.88; permutation *p* = 0.0065; *q* = 0.0195; **Fig. 4B**; **Supplementary Table S7**). The strongest positive and negative contributions to the fitted compositional gradient came from accessions in the VEB and RRSA gene families, respectively (**Supplementary Table S10**). This association persisted after individual site exclusions and exclusion of all four Stockholm-area WWTPs (**Supplementary Table S8**). Socioeconomic index and population aged ≥70 were not significantly associated with composition, and no demographic associations with richness, Shannon diversity, or total ARG CPM survived FDR correction (**Supplementary Tables S7** and **S9**). Regional antibiotic dispensing was also not significantly associated with matching resistance-class ARG abundance (**Supplementary Fig. S10**; **Supplementary Table S11**).

### 3.5. National distribution of SNP-confirmed and clinically prioritized resistance determinants

SNP verification identified resistance-associated accessions with differing prevalence across the 16 WWTPs. At the gene-family level, TUFAB, MLS23S, RPOB, A16S, GYRA, and TET16S contained at least one confirmed accession in all 16 catchments, whereas other families were less widely distributed (**Fig. 5A**). Overall, 573 of 1,763 candidate accession–sample records (32.5%) were SNP-confirmed, corresponding to 77 distinct MEGARes accessions confirmed in at least one WWTP (**Supplementary Fig. S11**). Confirmation proportions varied across resistance classes (**Supplementary Fig. S12**), and representative mutation-dependent accessions showed site-to-site variation in reported SNP read-count ratios (**Supplementary Fig. S13**). Among clinically prioritized resistance classes, the proportion of core ARG accessions differed substantially (**Fig. 5B**). Tetracycline and sulfonamide resistance showed the largest core fractions, with 57/168 (34%) and 19/61 (31%) accessions detected in all 16 WWTPs, respectively, followed by MLS resistance with 20/104 (19%). The remaining classes were dominated by non-core accessions, with comparatively small core fractions or, for glycopeptide and fosfomycin resistance, no core accessions.

**Figure 5.**
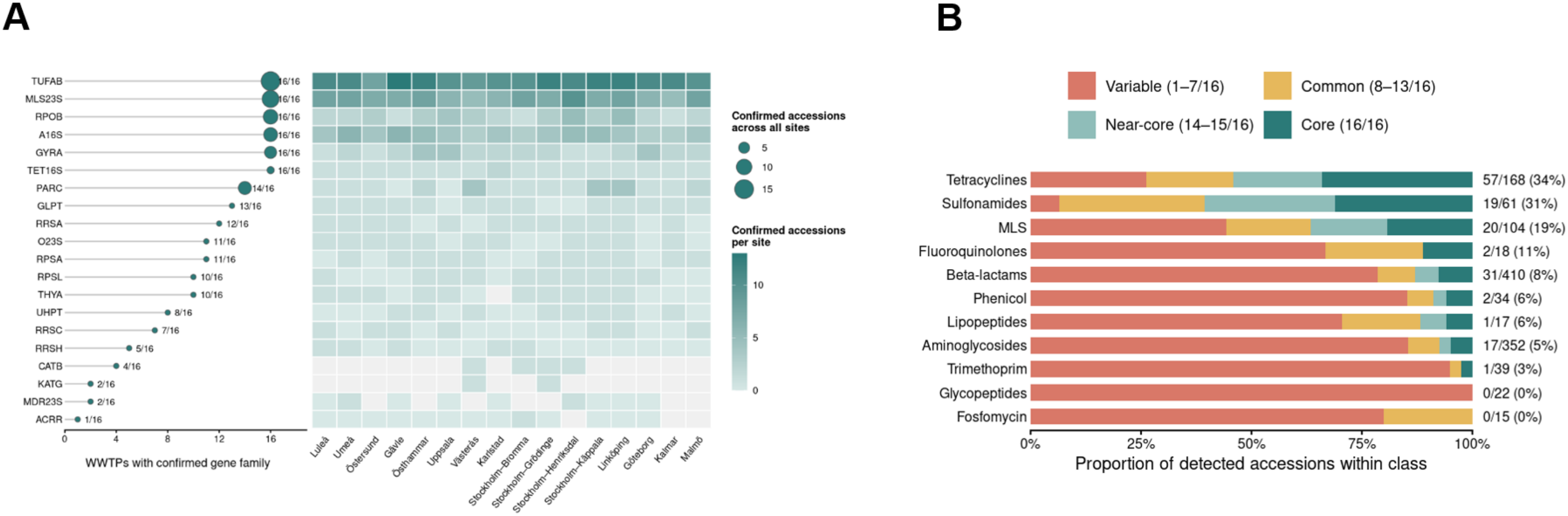
Distribution of SNP-confirmed resistance gene families and prevalence architecture of selected antibiotic-resistance classes across Swedish WWTPs. **(A)** Distribution of 20 gene families containing SNP-confirmed resistance accessions across the 16 wastewater treatment plants (WWTPs). The left panel shows the number of WWTPs with at least one confirmed accession in each family; point size represents the number of distinct confirmed MEGARes accessions within that family across all sites. Heatmap shading indicates the number of confirmed accessions per family at each WWTP. Grey cells indicate that no record was available for that family at that site. Accessions are database reference sequences. (**B**) Prevalence categories of detected ARG accessions within selected antibiotic-resistance classes. Accessions were classified as core (16/16 WWTPs), near-core (14–15/16), common (8– 13/16), or variable (1–7/16). Bar segments show the proportion of detected accessions within each class assigned to each category. Labels indicate core accessions divided by all detected accessions in the class, with the corresponding percentage. MLS, macrolide–lincosamide–streptogramin resistance.

## 4. Discussion

In this nationwide cross-sectional shotgun metagenomic survey, we define a Swedish wastewater resistome characterized by a substantial nationally shared component alongside catchment-level variation. A spatial core of 205 ARG accessions was detected across all 16 WWTPs, while less prevalent determinants showed site-specific abundance patterns. Compositional differences were not significantly associated with geographic distance, and geographically proximate WWTPs within the Stockholm region remained compositionally distinct. Greater population served was associated with higher ARG richness after adjustment for sequencing depth, while municipality-level foreign-born population percentage was associated with resistome composition. Variant-level analysis identified 77 distinct SNP-confirmed resistance accessions. These findings suggest that national wastewater AMR patterns reflect a shared resistance background together with variation related to individual catchment characteristics.

The distinction between shared and variable resistance determinants may be particularly important for surveillance. International metagenomic profiling of geographically separated WWTPs has identified a conserved wastewater resistome, suggesting that ubiquitous determinants can provide a reference background against which locally enriched or newly emerging signals are interpreted (Garner et al., 2024). In our study, core accessions represented only 13.1% of detected accessions but accounted for most ARG abundance within each WWTP. Core membership nevertheless depended on the detection threshold: all 205 primary core accessions remained core at GF = 0.10, which identified 131 additional core accessions. This overlap supports a consistently detected component, while demonstrating that its estimated size depends on filtering stringency. The variable fraction may carry greater discriminatory information about catchment-specific populations, exposures, or introductions.

The absence of a detectable geographic distance-decay relationship further suggests that geographic proximity alone is insufficient to predict resistome similarity at the national scale examined here. Hospital and community wastewater can harbor distinct resistomes, while domestic and industrial wastewater systems differ in resistome structure and the contributions of microbial communities, mobile genetic elements, and local environmental conditions (Chen et al., 2024; Lepper et al., 2023). Source-attribution analyses have also shown shifts from human gut-associated AMR carriers toward sewer-associated populations along wastewater pathways (Li et al., 2026). Differences in source contributions, sewer ecology, and microbial communities could contribute to the distinct Stockholm WWTP profiles, although these factors were not directly evaluated here. These findings suggest that catchment characteristics may warrant consideration alongside geographic coverage when selecting sentinel sites for national surveillance.

Population served was also associated with the amount of resistance diversity captured. Larger populations may contribute a broader range of microbial hosts, healthcare contacts, travel histories, and antimicrobial exposures, increasing the probability of detecting less prevalent ARGs. National wastewater surveillance across 163 sites in the United States similarly identified associations between AMR patterns and population-level characteristics, including social vulnerability and international travel (Kim et al., 2026). Our population–richness association remained positive under alternative filtering and catchment exclusions. Associations with core and non-core abundance did not survive FDR correction, suggesting that the richness finding should not be interpreted as evidence of a corresponding increase in ARG abundance. Adjustment for sequencing depth reduced a known technical source of variation, but the strong correlation between population served and wastewater flow prevented their independent contributions from being resolved.

Demographic characteristics provided an additional perspective on compositional variation. Previous wastewater surveillance has linked ARG patterns to social vulnerability indicators, including housing burden and access to health insurance (Kim et al., 2026). Municipality-level foreign-born population percentage was associated with resistome composition after adjustment for sequencing depth and population served, and this association persisted after individual site exclusions and exclusion of all Stockholm-area WWTPs. In comparison, longitudinal monitoring across socioeconomically diverse Calgary neighborhoods, which also assessed immigration-related characteristics, found broadly similar resistome profiles during COVID-related travel restrictions (Lee et al., 2025). However, foreign-born population percentage was strongly correlated with population served and age structure in our study, limiting separation of these related characteristics in a dataset of 16 sites. Municipal statistics also only approximate sewer-catchment populations. This finding should therefore be interpreted as an ecological association with catchment demographic context, without attributing resistance carriage or transmission to individuals or population groups. Larger studies with more detailed catchment information will be needed to distinguish demographic composition from correlated urban, environmental, and healthcare characteristics.

Regional antibiotic dispensing was not significantly associated with matching resistance-class ARG abundance. This finding is consistent with evidence that antibiotic use alone does not fully explain wastewater ARG patterns; a global sewage analysis found no significant overall association between antimicrobial usage and ARG abundance, while a national US study reported only a weak positive association (Kim et al., 2026; Njage et al., 2023). Exposure estimates in our study represented pharmacy dispensing across 12 regions, with multiple WWTPs sharing the same estimate, and excluded drugs administered directly in hospitals. The three-month average also captured only one exposure window preceding a single wastewater sampling period. Limited regional variation, exposure misclassification, and imprecise estimates may therefore have restricted our ability to detect associations. Longitudinal sampling linked to more geographically resolved dispensing and healthcare data would provide a stronger basis for evaluating these relationships.

The public health relevance of a resistance determinant depends not only on its prevalence but also on its genomic and microbial context. Plasmids carrying AMR genes can interact with broad bacterial host ranges and occupy highly connected positions within wastewater host–plasmid networks (Risely et al., 2024). Genome-resolved metagenomics has likewise shown that clinically relevant ARGs occur across diverse microbial hosts in wastewater (Silvester et al., 2025). These observations are relevant to the contrasting prevalence architecture of the resistance classes examined here; ubiquity should not automatically be equated with clinical importance, and locally variable determinants may remain important surveillance targets. Comparison of clinical and sewage resistomes across 33 countries found only partial concordance between the reservoirs (Thorn Alix et al., 2026). Wastewater should therefore be regarded as a complementary surveillance layer, with prioritization incorporating host identity, mobility, resistance mechanism, and clinical relevance alongside prevalence.

Analytical resolution also influences how wastewater AMR signals can be interpreted. Molecular approaches capture overlapping but non-identical components of the resistome, while selective culture enrichment can improve recovery of rare clinically important ARGs, including carbapenemase genes (Acosta et al., 2025; Drane et al., 2025). Richness, composition, detection of rare threats, and confirmation of resistance-associated substitutions should therefore be treated as distinct surveillance endpoints. Variant-level confirmation is particularly important when resistance depends on defined substitutions, because detection of the underlying gene does not establish a resistant allele. Recent wastewater metagenomic work has also demonstrated microdiversity among resistance determinants, with closely related variants differing in their trajectories under selection and horizontal gene transfer (Brown et al., 2024). The reduction from candidate records to SNP-confirmed accessions in our analysis illustrates the value of this additional verification. Likewise, temporal stability remains a key dimension of a national wastewater baseline. Longitudinal studies have demonstrated seasonal and source-associated changes in sewage microbial communities and ARG abundance, while wastewater treatment can further restructure resistome profiles (Becsei et al., 2024; Honda et al., 2023; Rajput et al., 2025). The core identified here is therefore a spatial core for the sampling period. Repeated influent sampling will be required to establish which determinants form a persistent national background and which reflect seasonal or episodic enrichment.

Strengths of this study include its broad geographic coverage across 16 WWTPs serving approximately 39.7% of Sweden’s population, as well as a common analytical workflow, explicit threshold assessment, sequencing-depth adjustment, and separate evaluation of mutation-dependent resistance. Several limitations nevertheless define the scope of the conclusions. Each WWTP was represented by one sample without technical replicates, limiting assessment of temporal and technical variability, particularly for less abundant ARGs. Differences in the detectability of low-abundance accessions may persist after adjustment for sequencing depth. The small number of sites limited statistical power and adjustment for correlated catchment characteristics. Short-read metagenomics did not resolve most ARGs to microbial hosts or genomic contexts, limiting inference about pathogenicity and mobility. Furthermore, CPM expresses abundance relative to sequencing depth and does not estimate absolute ARG concentration or daily discharge. Differences in reference gene length can also affect CPM comparisons across accessions. Detection of an ARG or resistance-associated SNP should therefore not be interpreted as evidence of resistance in a specific pathogen or patient population.

In conclusion, this nationwide study establishes a population-level baseline for wastewater AMR surveillance in Sweden. Nationally shared and locally variable determinants, catchment characteristics, and SNP-confirmed resistance accessions capture distinct dimensions of the wastewater resistome. Longitudinal and genome-resolved monitoring integrated with clinical, demographic, and antimicrobial-use data will be important for determining which signals are sufficiently stable and clinically informative to support public health surveillance.

## Ethics statement

This study was based exclusively on pooled influent wastewater samples collected at wastewater treatment plants. It did not involve intervention, contact with individuals, individual-level data, or identifiable human material. Therefore, ethics approval for human-subject research was not required.

## Data Availability

The datasets supporting the conclusions of this article are available in the NCBI BioProject repository under accession number PRJNA1354877.

https://www.ncbi.nlm.nih.gov/bioproject/?term=PRJNA1354877

## Acknowledgments

We gratefully acknowledge the participating wastewater treatment plants for their efforts in sampling. We also thank the laboratory personnel of the Swedish Environmental Epidemiology Center (SEEC) for performing the sample processing, in particular Filip Petrini for his work preparing the samples for sequencing.

## CRediT author contributions

M.A.M: Conceptualization, Methodology, Investigation, Formal analysis, Data curation, Visualization, Writing – original draft, Writing – review and editing. M.S.S: Investigation, Writing – review and editing. A.J.S.: Resources, Methodology, Writing – review and editing. J.L.: Writing – review and editing. L.S.A.M.: Conceptualization, Resources, Supervision, Project administration, Writing – review and editing.

