## Supplementary materials for "Nationwide metagenomic characterization of shared and catchment-specific wastewater resistomes in Sweden"

***for***

*Correspondence: mariano.molina.beitia@ki.se

### Supplementary Figures

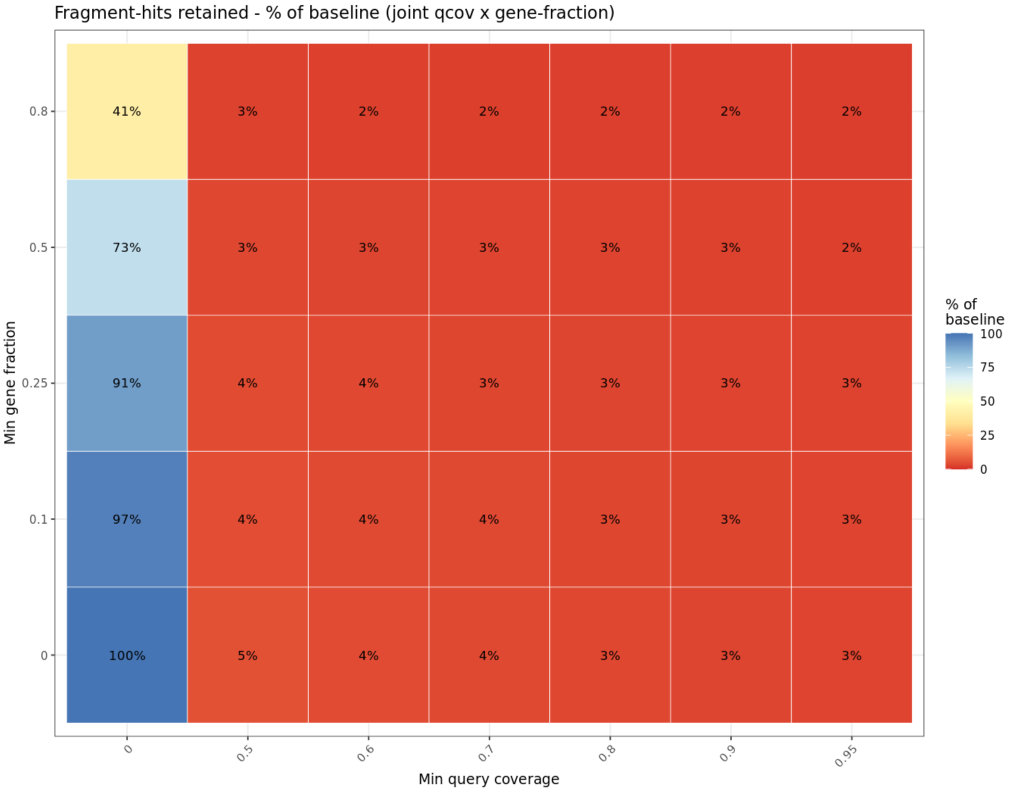


**Supplementary Figure S1. Effect of query-coverage and gene-fraction thresholds on retained AMR fragment hits.** Percentage of classified AMR fragment hits retained across 35 combinations of minimum query coverage (QC; 0, 0.50, 0.60, 0.70, 0.80, 0.90, and 0.95) and minimum gene fraction (GF; 0, 0.10, 0.25, 0.50, and 0.80). Values represent the mean percentage of fragment hits retained across the 16 wastewater samples relative to the unfiltered QC = 0/GF = 0 condition.

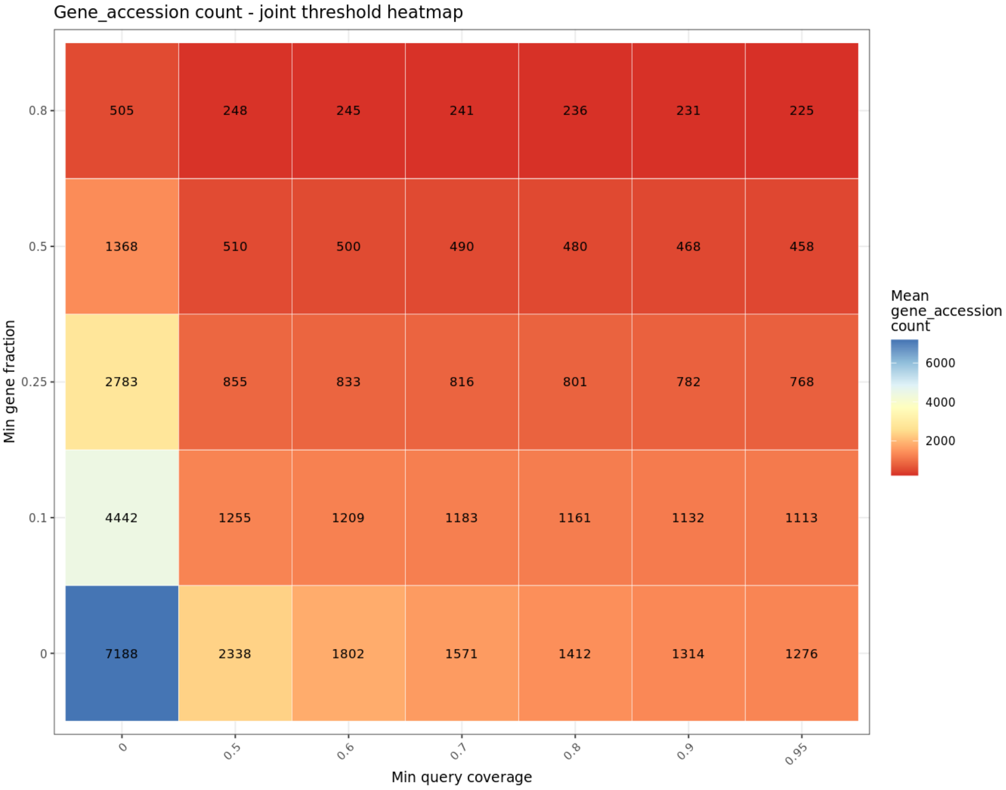


**Supplementary Figure S2. Effect of query-coverage and gene-fraction thresholds on the number of detected MEGARes accessions.** Mean number of detected MEGARes accessions across the 16 wastewater samples for each of 35 combinations of minimum query coverage (QC; 0, 0.50, 0.60, 0.70, 0.80, 0.90, and 0.95) and minimum gene fraction (GF; 0, 0.10, 0.25, 0.50, and 0.80). Values within heatmap cells indicate the mean number of accessions retained at each threshold combination.

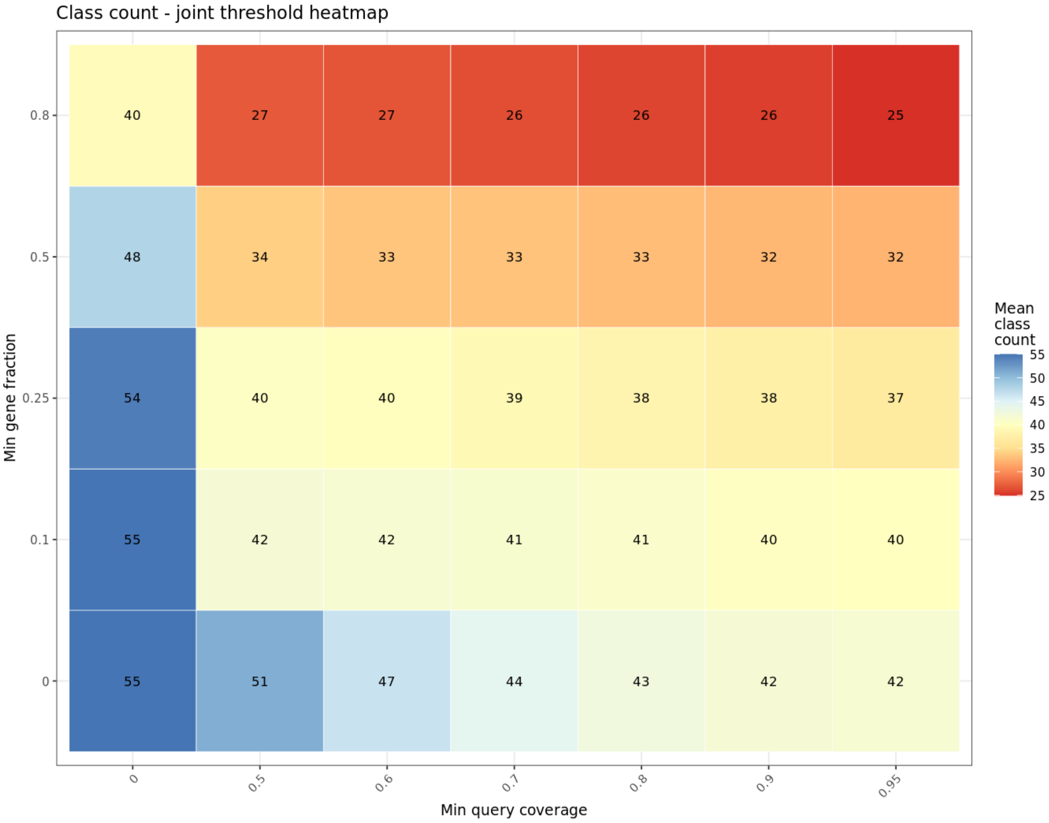


**Supplementary Figure S3. Effect of query-coverage and gene-fraction thresholds on detected resistance-class diversity.** Mean number of AMR classes detected across the 16 WWTPs for each of 35 combinations of minimum query coverage (QC; 0, 0.50, 0.60, 0.70, 0.80, 0.90, and 0.95) and minimum gene fraction (GF; 0, 0.10, 0.25, 0.50, and 0.80). Values within heatmap cells indicate the mean number of resistance classes detected at each threshold combination.

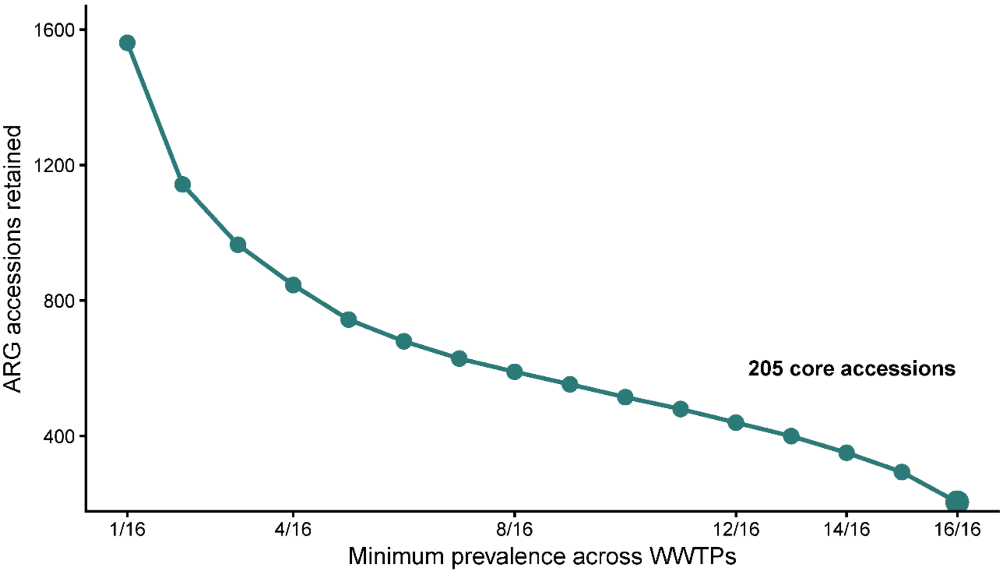


**Supplementary Figure S4. Prevalence distribution of ARG accessions across Swedish WWTPs.** Number of antimicrobial resistance gene (ARG) accessions meeting progressively higher minimum prevalence thresholds across the 16 wastewater treatment plants (WWTPs). Of the 1,561 accessions detected in at least one WWTP, 205 were detected in all 16 WWTPs and defined the spatial core resistome for the sampling period.

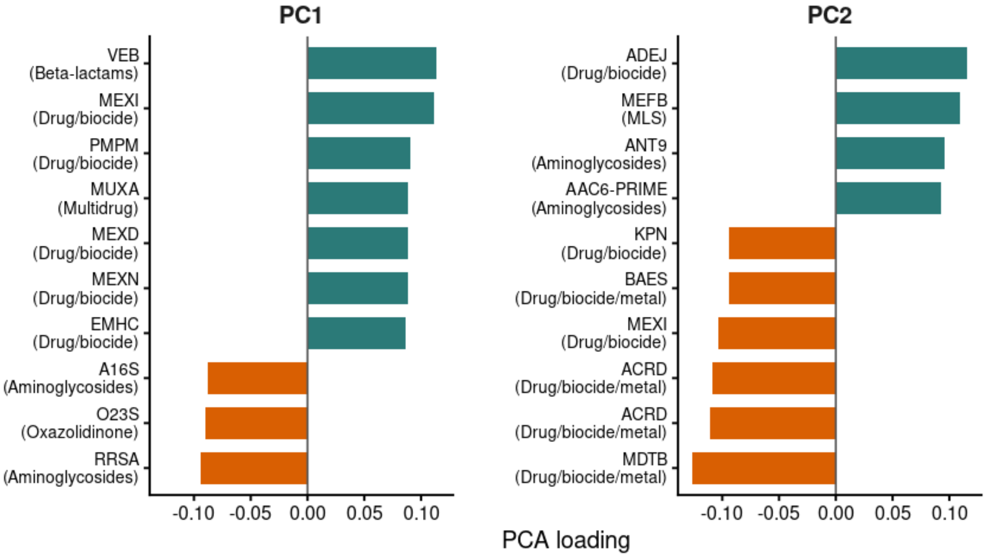


**Supplementary Figure S5. ARG accessions contributing most strongly to resistome principal components.** The ten ARG accessions with the largest absolute loadings on principal component 1 (PC1) and principal component 2 (PC2) from PCA of centered log-ratio-transformed ARG profiles. Bar lengths indicate signed loadings; teal and orange distinguish positive and negative loadings, respectively. Labels show gene-family names with resistance classes in parentheses. Repeated gene-family labels represent distinct MEGARes accessions. Loading signs indicate opposite directions along each axis.

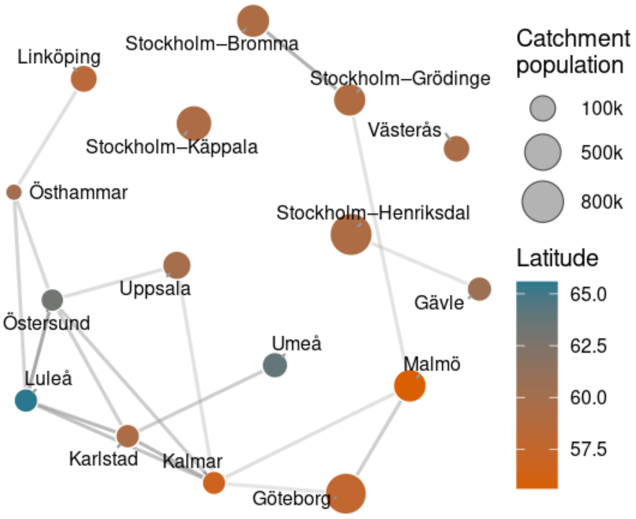


**Supplementary Figure S6. Network of resistome similarity among Swedish WWTPs.** Nodes represent the 16 wastewater treatment plants (WWTPs), with size indicating population served and colour indicating latitude. Edges connect WWTP pairs whose Aitchison distances fall within the lowest 15% of all pairwise distances, calculated from centered log-ratio-transformed ARG profiles. Node positions were generated using a force-directed layout. Edges indicate compositional similarity.

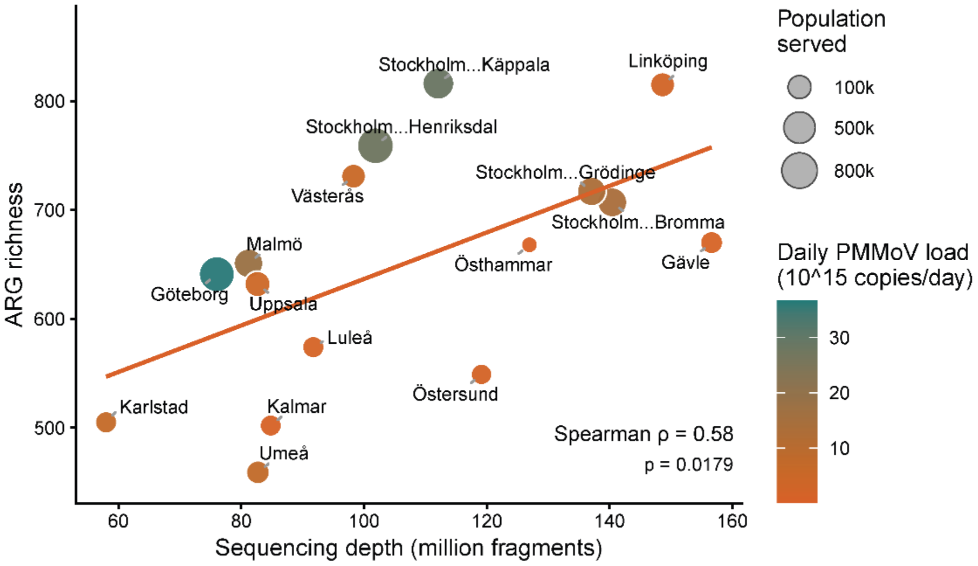


**Supplementary Figure S7**. **Association between sequencing depth and ARG richness across Swedish WWTPs.** Relationship between sequencing depth, expressed as millions of post-trimming paired-end fragments, and detected antimicrobial resistance gene (ARG) accession richness across the 16 wastewater treatment plants (WWTPs). Point size represents population served, and colour indicates total daily pepper mild mottle virus (PMMoV) load, calculated as concentration multiplied by wastewater flow and expressed in $10^{15}$ copies/day. The line shows an ordinary least-squares fit for visualization.

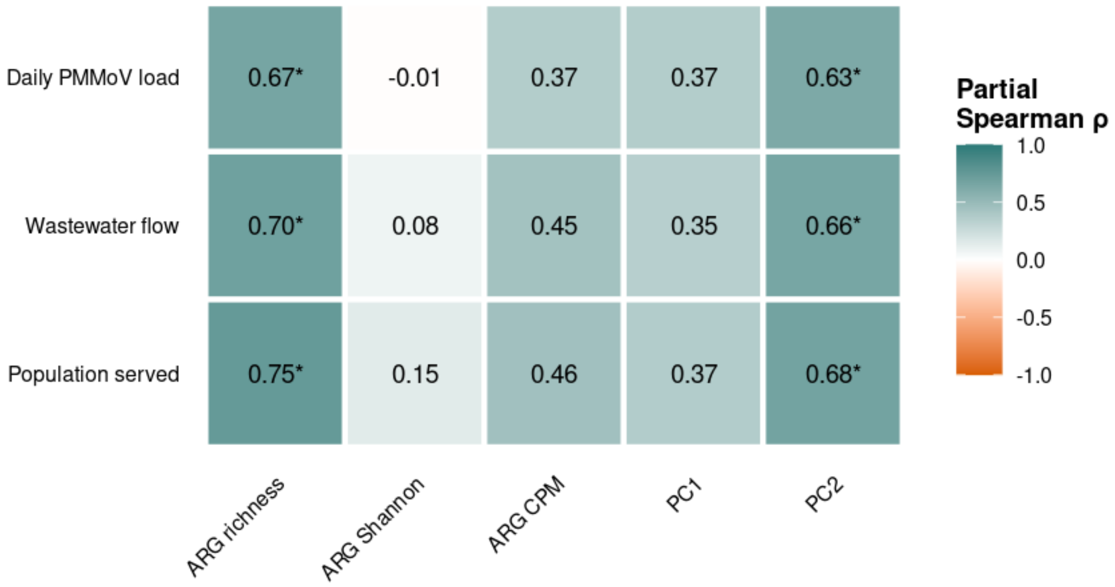


**Supplementary Figure S8. Sequencing depth-adjusted associations between catchment characteristics and resistome features across Swedish WWTPs.** Heatmap of partial Spearman correlations between population served, wastewater flow, or total daily pepper mild mottle virus (PMMoV) load and five resistome features across the 16 wastewater treatment plants (WWTPs), controlling for sequencing depth. Resistome features comprise ARG accession richness, Shannon diversity, total ARG counts per million sequenced fragments (CPM), and the first two principal component scores (PC1 and PC2) from PCA of CLR-transformed ARG profiles. Daily PMMoV load was calculated as concentration multiplied by wastewater flow. Cell values and colors indicate partial Spearman’s $\rho$. Asterisks indicate FDR-adjusted $q < 0.05$ across the 15 comparisons.

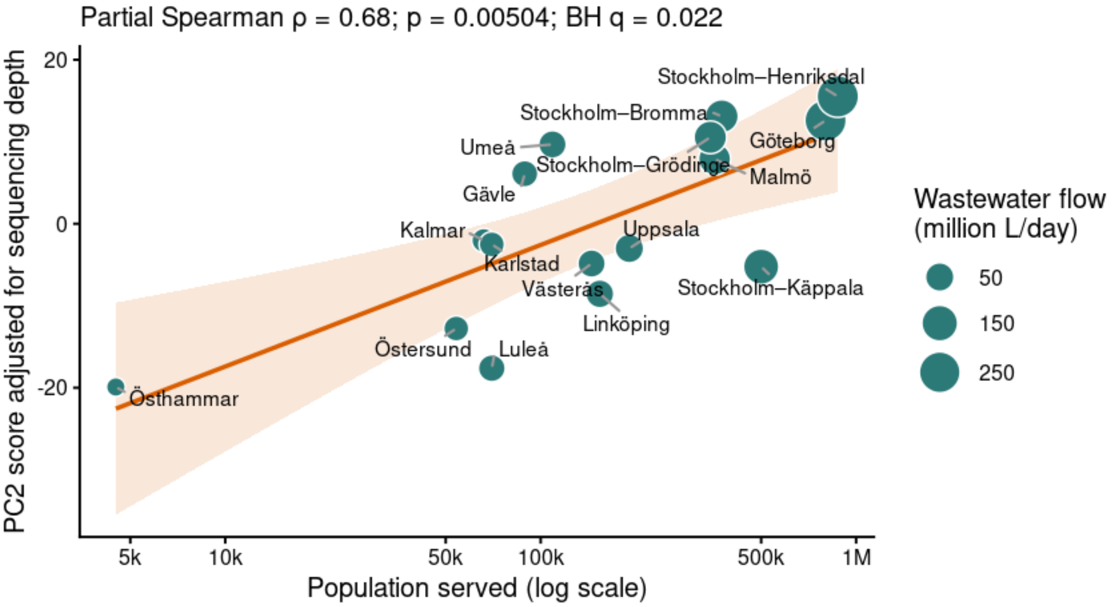


**Supplementary Figure S9. Association between population served and sequencing depth-adjusted resistome PC2 scores across Swedish WWTPs.** Relationship between population served and principal component 2 (PC2) scores from PCA of centered log-ratio-transformed ARG profiles across the 16 WWTPs. Points show PC2 scores adjusted to the median log10 sequencing depth using a linear model containing log10 sequencing depth and log10 population served. Point size represents wastewater flow. The line and shaded band show the fitted mean and its 95% confidence interval at that reference depth; population served is displayed on a logarithmic axis. The annotation reports the partial Spearman correlation controlling for sequencing depth, its two-sided *p*-value, and the FDR-adjusted *q*-value across the 15 comparisons shown in Supplementary Figure S8.

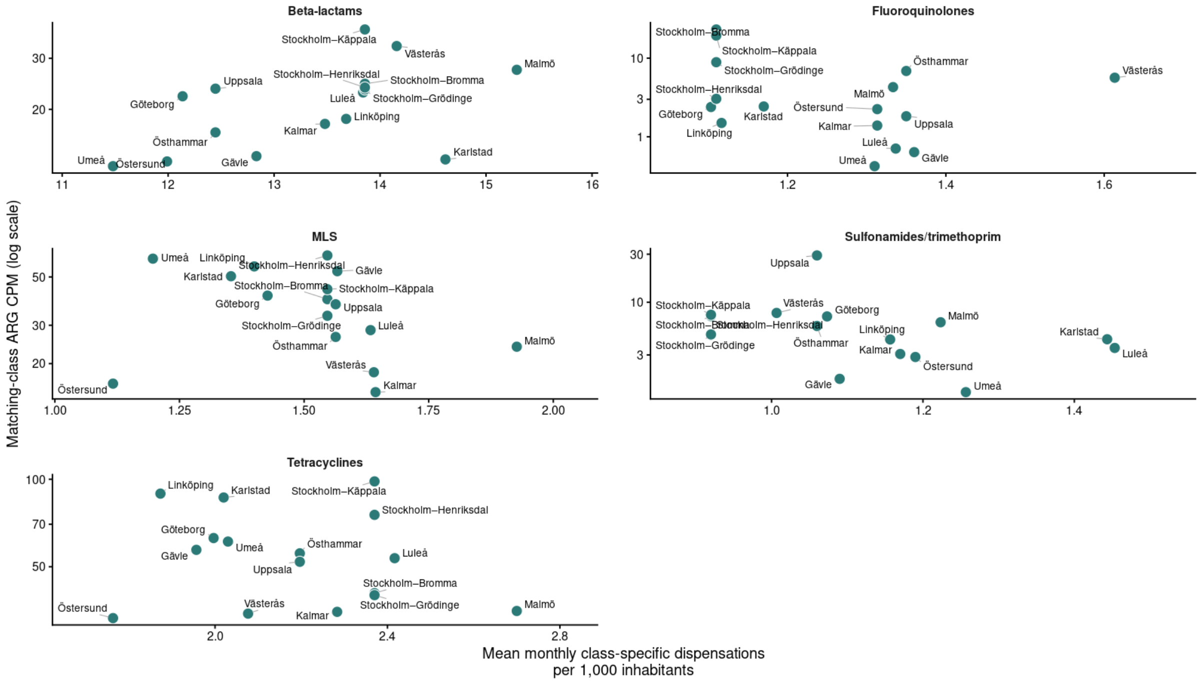


**Supplementary Figure S10. Regional antibiotic dispensing and matching resistance-class ARG abundance across Swedish WWTPs.** Relationships between mean monthly antibiotic-class-specific pharmacy dispensations per 1,000 inhabitants during February–April 2024 and matching resistance-class ARG abundance in wastewater sampled in May 2024. Panels show beta-lactams, fluoroquinolones, macrolides–lincosamides–streptogramins (MLS), sulfonamides/trimethoprim, and tetracyclines. Each point represents one of the 16 WWTPs, assigned the dispensing estimate for its corresponding region; sites within the same region share exposure estimates. ARG abundance was calculated as summed class-specific counts per million sequenced fragments (CPM) and is displayed on logarithmic y-axes. Axis ranges vary among panels. The plots show unadjusted observations; statistical associations were evaluated using sequencing depth-adjusted models with region-clustered inference.

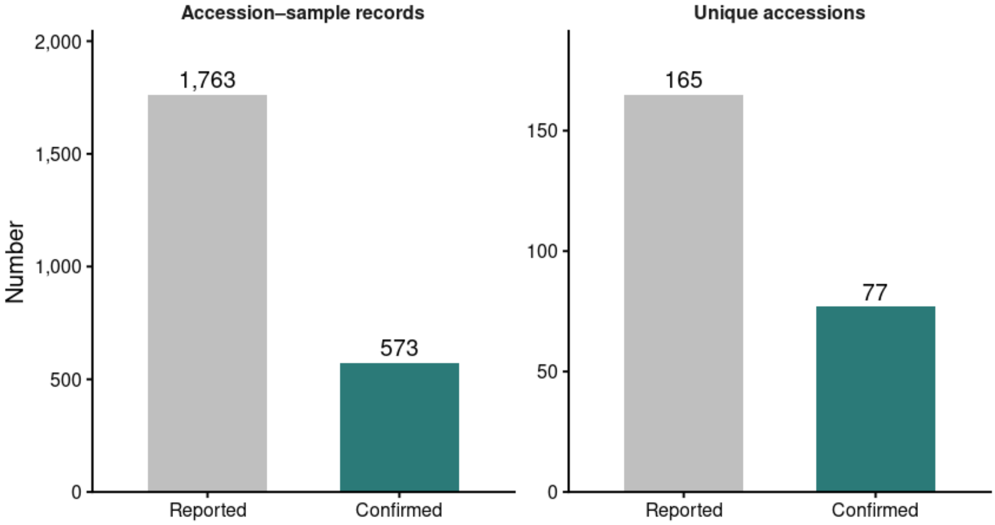


**Supplementary Figure S11. Overview of SNP verification of mutation-dependent AMR accessions**. Numbers of reported and SNP-confirmed accession–sample records (left) and distinct MEGARes accessions (right) across the 16 WWTPs. Of 1,763 reported candidate accession–sample records, 573 (32.5%) were SNP-confirmed. These records represented 77 distinct accessions confirmed in at least one sample, out of 165 candidate accessions. Grey bars indicate reported candidates, and teal bars indicate the SNP-confirmed subset.

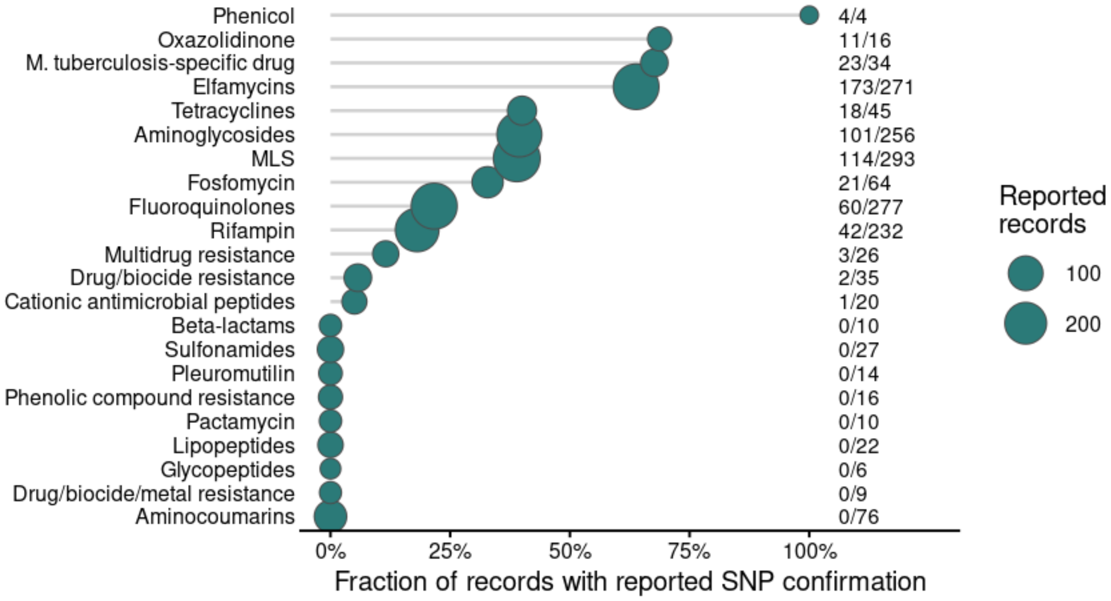


**Supplementary Figure S12. SNP-confirmation proportions across AMR classes.** Proportion of reported candidate mutation-dependent accession–sample records with SNP confirmation, stratified by resistance class across the 16 wastewater treatment plants. Point position indicates the percentage of records confirmed within each class, and point size represents the total number of reported candidate records. Labels show confirmed records divided by candidate records. Classes are ordered by decreasing confirmation proportion. MLS, macrolide–lincosamide–streptogramin resistance.

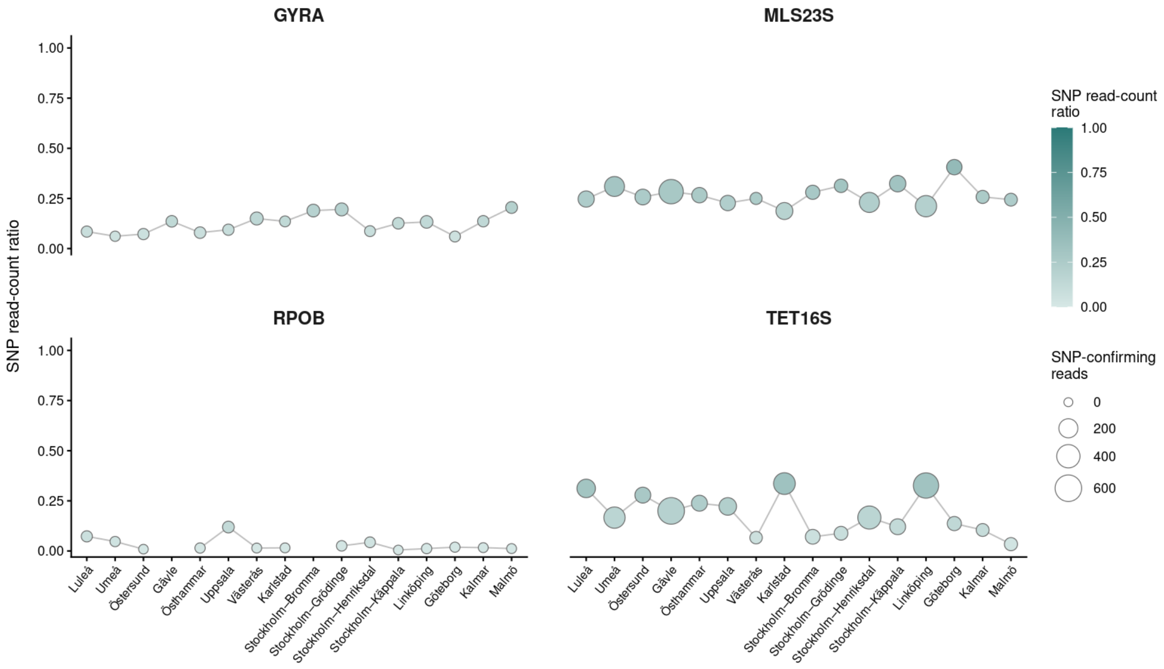


**Supplementary Figure S13. SNP read-count ratios for selected mutation-dependent resistance accessions across Swedish WWTPs.** Profiles of one representative MEGARes accession from each of the *GYRA*, *MLS23S*, *RPOB*, and *TET16S* gene families across the 16 WWTPs. Accessions were selected within each family by highest confirmed-site prevalence, followed by highest summed SNP-confirming read count. Ratios were calculated as the reported SNP-confirming read count divided by the reported SNP-position covering-read count. Point size represents SNP-confirming read count, and shading indicates the ratio. Connecting lines serve as visual guides across sites, with gaps indicating unavailable or unconfirmed values.

### Supplementary Tables

**Supplementary Table S1. Characteristics of the wastewater treatment plants and samples included in the study**.

| City | Population served | Wastewater flow (L/day) | PMMoV copies/L | PMMoV copies/day/inhabitant | Sequencing depth |
| --- | --- | --- | --- | --- | --- |
| Gävle | 89,000 | 31,152,000 | 56,491,640 | 19,773,343,571 | 156,622,430 |
| Göteborg | 800,000 | 263,520,000 | 138,934,111 | 45,764,896,053 | 76,030,927 |
| Kalmar | 66,000 | 15,179,000 | 75,878,616 | 17,450,931,930 | 84,815,736 |
| Karlstad | 70,000 | 22,560,000 | 314,787,773 | 101,452,000,000 | 57,996,467 |
| Linköping | 154,000 | 44,097,000 | 66,309,694 | 18,987,393,384 | 148,635,013 |
| Luleå | 70,000 | 34,873,000 | 53,093,304 | 26,450,325,348 | 91,749,107 |
| Malmö | 356,000 | 92,551,000 | 195,128,188 | 50,728,395,947 | 81,194,221 |
| Stockholm–Bromma | 375,000 | 107,136,000 | 134,068,707 | 38,302,893,312 | 140,450,971 |
| Stockholm–Grödinge | 345,000 | 99,672,000 | 134,570,605 | 38,878,032,893 | 137,081,594 |
| Stockholm–Henriksdal | 875,000 | 267,840,000 | 103,878,561 | 31,797,524,228 | 101,874,332 |
| Stockholm–Käppala | 500,000 | 142,560,000 | 201,306,892 | 57,396,621,124 | 112,112,491 |
| Umeå | 109,000 | 40,350,000 | 200,843,551 | 74,348,965,759 | 82,713,728 |
| Uppsala | 191,000 | 51,334,000 | 89,368,286 | 24,019,013,657 | 82,654,296 |
| Västerås | 145,000 | 40,113,895 | 146,438,359 | 40,511,813,647 | 98,306,527 |
| Östhammar | 4,500 | 1,284,000 | 95,069,460 | 27,126,485,952 | 126,945,787 |
| Östersund | 54,000 | 22,096,000 | 96,051,486 | 39,302,845,201 | 119,154,383 |

**Supplementary Table S2. Results of the AMR++ coverage-threshold sweep across combinations of minimum query coverage and gene fraction.**

| QC | GF | Mean classified alignments | Mean classified fragment hits | Fragment hits retained (%) | Mean MEGARes accessions | Mean resistance classes |
| --- | --- | --- | --- | --- | --- | --- |
| 0 | 0 | 1,110,571 | 559,877 | 100 | 7,187.70 | 55 |
| 0 | 0.1 | 1,081,961 | 545,565 | 97.4 | 4,441.90 | 55 |
| 0 | 0.25 | 1,013,039 | 510,856 | 91.2 | 2,782.80 | 54.4 |
| 0 | 0.5 | 823,362 | 415,490 | 74.2 | 1,368.20 | 47.9 |
| 0 | 0.8 | 473,171 | 239,715 | 42.8 | 505.2 | 39.6 |
| 0.5 | 0 | 48,211 | 28,000 | 5 | 2,338.30 | 51.1 |
| 0.5 | 0.1 | 43,644 | 25,107 | 4.5 | 1,254.70 | 41.9 |
| **0.5** | **0.25** | **40,110** | **22,847** | **4.1** | **854.9** | **40.4** |
| 0.5 | 0.5 | 34,671 | 19,580 | 3.5 | 510 | 33.9 |
| 0.5 | 0.8 | 26,631 | 14,860 | 2.7 | 248.1 | 26.9 |
| 0.6 | 0 | 40,281 | 23,173 | 4.1 | 1,801.90 | 46.6 |
| 0.6 | 0.1 | 38,273 | 21,852 | 3.9 | 1,209.10 | 41.5 |
| 0.6 | 0.25 | 35,694 | 20,181 | 3.6 | 832.7 | 39.9 |
| 0.6 | 0.5 | 31,488 | 17,661 | 3.2 | 500.2 | 33.3 |
| 0.6 | 0.8 | 24,858 | 13,798 | 2.5 | 244.7 | 26.6 |
| 0.7 | 0 | 36,383 | 20,773 | 3.7 | 1,571.10 | 44.2 |
| 0.7 | 0.1 | 35,200 | 19,994 | 3.6 | 1,182.70 | 41.4 |
| 0.7 | 0.25 | 32,975 | 18,566 | 3.3 | 816.5 | 39.1 |
| 0.7 | 0.5 | 29,456 | 16,465 | 2.9 | 490.1 | 33.2 |
| 0.7 | 0.8 | 23,591 | 13,079 | 2.3 | 240.7 | 26.3 |
| 0.8 | 0 | 33,395 | 18,954 | 3.4 | 1,412.50 | 42.7 |
| 0.8 | 0.1 | 32,652 | 18,475 | 3.3 | 1,160.60 | 41 |
| 0.8 | 0.25 | 30,786 | 17,281 | 3.1 | 800.8 | 38.2 |
| 0.8 | 0.5 | 27,802 | 15,522 | 2.8 | 480.4 | 32.8 |
| 0.8 | 0.8 | 22,538 | 12,495 | 2.2 | 236.5 | 25.9 |
| 0.9 | 0 | 30,671 | 17,280 | 3.1 | 1,313.90 | 41.9 |
| 0.9 | 0.1 | 30,141 | 16,946 | 3 | 1,132.10 | 40.2 |
| 0.9 | 0.25 | 28,706 | 16,058 | 2.9 | 782 | 37.5 |
| 0.9 | 0.5 | 26,080 | 14,526 | 2.6 | 467.6 | 32.4 |
| 0.9 | 0.8 | 21,363 | 11,845 | 2.1 | 230.8 | 25.6 |
| 0.95 | 0 | 29,245 | 16,445 | 2.9 | 1,276.10 | 41.6 |
| 0.95 | 0.1 | 28,768 | 16,149 | 2.9 | 1,112.60 | 39.9 |
| 0.95 | 0.25 | 27,504 | 15,387 | 2.7 | 768.1 | 36.7 |
| 0.95 | 0.5 | 25,018 | 13,944 | 2.5 | 458.3 | 32.2 |
| 0.95 | 0.8 | 20,552 | 11,410 | 2 | 225.2 | 24.9 |

Values represent means across the 16 wastewater samples. Fragment hits retained (%) were calculated relative to the unfiltered QC = 0/GF = 0 condition. The primary analysis threshold (QC = 0.50, GF = 0.25) is shown in bold.

##### Supplementary Table S3. Sensitivity of ARG detection and the population–richness association to gene-fraction thresholds.

| Gene fraction | Detected ARG accessions | Core accessions | Mean richness (range) | Population β | 95% CI | *p*-value | Model $R^2$ |
|---|---|---|---|---|---|---|---|
| 0.10 | 2,402 | 336 | 954.8 (774–1,179) | 119.52 | 30.20–208.84 | 0.0126 | 0.605 |
| 0.25 (primary) | 1,561 | 205 | 649.8 (459–816) | 89.93 | 13.65–166.21 | 0.0243 | 0.569 |

Query coverage was fixed at 0.50 across 16 WWTPs; core accessions were detected at all sites. Population β represents the richness change per tenfold population increase, adjusted for $\log_{10}$ sequencing depth; *p*-values are unadjusted. Model $R^2$ includes both predictors. All 205 primary core accessions were core at GF = 0.10 (Jaccard similarity = 0.610).

##### Supplementary Table S4. Sensitivity of the population–ARG richness association to exclusion of the smallest and largest catchments.

| Analysis | WWTPs included, *n* | Population β | 95% CI | *p*-value | Model $R^2$ |
|---|---|---|---|---|---|
| All sites | 16 | 89.93 | 13.65 to 166.21 | 0.0243 | 0.569 |
| Exclude Östhammar (smallest population) | 15 | 162.82 | 67.32 to 258.32 | 0.0030 | 0.702 |
| Exclude Stockholm–Henriksdal (largest population) | 15 | 81.68 | −3.20 to 166.57 | 0.0579 | 0.548 |
| Exclude both | 14 | 163.17 | 49.83 to 276.51 | 0.0089 | 0.678 |

Population β represents the change in ARG richness per tenfold population increase, adjusted for $\log_{10}$ sequencing depth. Model $R^2$ includes both predictors. Two-sided *p*-values are unadjusted.

**Supplementary Table S5. Associations between population served and core and non-core resistome abundance.**

| WWTP | Foreign-born population (%) | Socioeconomic index | Population aged ≥70 (%) |
| --- | --- | --- | --- |
| Gävle | 16.5 | 10.3 | 16.0 |
| Göteborg | 29.6 | 9.6 | 11.4 |
| Kalmar | 15.8 | 8.2 | 15.4 |
| Karlstad | 14.7 | 8.4 | 15.7 |
| Linköping | 18.8 | 9.2 | 13.5 |
| Luleå | 12.4 | 7.0 | 16.0 |
| Malmö | 35.9 | 12.9 | 11.0 |
| Stockholm–Bromma | 30.0 | 7.4 | 11.0 |
| Stockholm–Grödinge | 36.0 | 10.4 | 12.0 |
| Stockholm–Henriksdal | 26.0 | 7.3 | 12.0 |
| Stockholm–Käppala | 27.0 | 6.1 | 13.0 |
| Umeå | 13.3 | 6.9 | 13.1 |
| Uppsala | 23.1 | 8.6 | 12.7 |
| Västerås | 24.7 | 9.5 | 14.8 |
| Östersund | 10.7 | 7.7 | 16.9 |
| Östhammar | 10.0 | 8.5 | 21.8 |

Data are from Persson *et al.* (2026) (Persson et al., 2026), Supplementary Table A.1. The socioeconomic index averages education, economic-standard and assistance/unemployment indicators; higher values indicate greater vulnerability. Stockholm estimates are population-weighted. Municipal values serve as proxies for WWTP catchments.

#### Supplementary Table S6. Municipality-level demographic characteristics assigned to the 16 WWTPs.

| Outcome | Population coefficient (β) | 95% CI | *p*-value | *q*-value | Model $R^2$ |
| --- | --- | --- | --- | --- | --- |
| $Log_{10}$ core ARG abundance (CPM) | 0.040 | −0.064 to 0.144 | 0.4197 | 0.4197 | 0.075 |
| $Log_{10}$ non-core ARG abundance (CPM) | 0.120 | 0.008 to 0.232 | 0.0378 | 0.1133 | 0.302 |
| Core share of total ARG abundance (%) | −3.75 | −8.85 to 1.35 | 0.1358 | 0.2038 | 0.219 |

Models included 16 WWTPs and adjusted for $log_{10}$ sequencing depth. β represents the outcome change per tenfold population increase; core-share changes are in percentage points. Core comprises 205 accessions detected at all sites. Model $R^2$ includes both predictors; FDR *q*-values are corrected across the three tests.

#### Supplementary Table S7. Associations of demographic characteristics with overall resistome composition.

| Demographic predictor | Unique $R^2$ | Pseudo-F | Permutation *p*-value | *q*-value |
| --- | ---: | ---: | ---: | ---: |
| Foreign-born population | 0.113 | 1.882 | 0.0065 | 0.0195 |
| Socioeconomic index | 0.064 | 0.999 | 0.3775 | 0.5663 |
| Population aged ≥70 | 0.055 | 0.840 | 0.7672 | 0.7672 |

Partial RDA models adjusted for $log_{10}$ sequencing depth and $log_{10}$ population served (16 WWTPs). Unique $R^2$ refers to total CLR-transformed variation. P-values used 9,999 residual permutations; FDR *q*-values are corrected across the three tests.

**Supplementary Table S8. Sensitivity analyses of the association between municipality-level foreign-born population percentage and resistome composition.**

| Analysis | WWTPs included, $n$ | Unique $R^2$ | Pseudo-F | Permutation $p$-value |
| --- | --- | --- | --- | --- |
| All sites | 16 | 0.113 | 1.882 | 0.0065 |
| Exclude Gävle | 15 | 0.106 | 1.653 | 0.0078 |
| Exclude Göteborg | 15 | 0.120 | 1.874 | 0.0131 |
| Exclude Kalmar | 15 | 0.120 | 1.859 | 0.0109 |
| Exclude Karlstad | 15 | 0.118 | 1.824 | 0.0113 |
| Exclude Linköping | 15 | 0.117 | 1.821 | 0.0122 |
| Exclude Luleå | 15 | 0.120 | 1.849 | 0.0124 |
| Exclude Malmö | 15 | 0.116 | 1.808 | 0.0110 |
| Exclude Östhammar | 15 | 0.114 | 1.783 | 0.0137 |
| Exclude Östersund | 15 | 0.131 | 2.071 | 0.0034 |
| Exclude Stockholm–Bromma | 15 | 0.117 | 1.792 | 0.0103 |
| Exclude Stockholm–Grödinge | 15 | 0.116 | 1.785 | 0.0093 |
| Exclude Stockholm–Henriksdal | 15 | 0.108 | 1.670 | 0.0143 |
| Exclude Stockholm–Käppala | 15 | 0.122 | 1.929 | 0.0077 |
| Exclude Umeå | 15 | 0.104 | 1.596 | 0.0155 |
| Exclude Uppsala | 15 | 0.119 | 1.872 | 0.0091 |
| Exclude Västerås | 15 | 0.113 | 1.764 | 0.0067 |
| Exclude all four Stockholm WWTPs | 12 | 0.133 | 1.587 | 0.0402 |

Partial RDA models adjusted for $\log_{10}$ sequencing depth and $\log_{10}$ population served, retaining the original CLR transformation. Unique $R^2$ refers to total variation within each subset. Unadjusted $p$-values used 9,999 reduced-model residual permutations.

**Supplementary Table S9. Associations of demographic characteristics with ARG richness, Shannon diversity, and abundance.**

| Outcome | Demographic predictor | β | 95% CI | *p*-value | *q*-value |
| --- | --- | --- | --- | --- | --- |
| ARG richness | Foreign-born population | 45.41 | −36.56 to 127.38 | 0.2507 | 0.4882 |
| ARG richness | Socioeconomic index | 4.08 | −22.58 to 30.73 | 0.7447 | 0.7480 |
| ARG richness | Population aged ≥70 | 291.21 | −140.87 to 723.28 | 0.1677 | 0.4882 |
| ARG Shannon diversity | Foreign-born population | 0.301 | 0.060 to 0.542 | 0.0185 | 0.1665 |
| ARG Shannon diversity | Socioeconomic index | 0.060 | −0.026 to 0.147 | 0.1538 | 0.4882 |
| ARG Shannon diversity | Population aged ≥70 | 0.413 | −1.223 to 2.048 | 0.5928 | 0.7480 |
| Log10 ARG CPM | Foreign-born population | −0.016 | −0.123 to 0.091 | 0.7480 | 0.7480 |
| Log10 ARG CPM | Socioeconomic index | −0.015 | −0.047 to 0.016 | 0.3165 | 0.4882 |
| Log10 ARG CPM | Population aged ≥70 | 0.262 | −0.294 to 0.818 | 0.3255 | 0.4882 |

Separate linear models adjusted for $\log_{10}$ sequencing depth and $\log_{10}$ population served (16 WWTPs). β represents change per 10-percentage-point increase in demographic percentages or per socioeconomic-index point. FDR *q*-values are corrected across the nine tests.

#### Supplementary Table S10. ARG accessions with the strongest positive and negative loadings on the demographic RDA axis.

| MEGARes accession | Gene family | Resistance class | RDA1 loading |
| --- | --- | --- | --- |
| MEG_7667 | VEB | Beta-lactams | +0.1321 |
| MEG_6175 | SDEY | Drug and biocide resistance | +0.0999 |
| MEG_3915 | MEXI | Drug and biocide resistance | +0.0886 |
| MEG_7876 | AAC6-PRIME | Aminoglycosides | +0.0852 |
| MEG_4030 | MPHA | MLS | +0.0845 |
| MEG_6145 | RRSA | Aminoglycosides | −0.1208 |
| MEG_4223 | O23S | Oxazolidinone | −0.0986 |
| MEG_7167 | TETO | Tetracyclines | −0.0887 |
| MEG_410 | ACRF | Drug and biocide resistance | −0.0882 |
| MEG_3752 | MDTF | Drug and biocide resistance | −0.0865 |

The table shows the five largest positive and five most negative unit-normalized loadings from the partial RDA adjusted for sequencing depth and population served. RDA1 was oriented toward increasing municipality-level foreign-born population percentage. Loadings describe contributions to the fitted gradient. The permutation test applies to the overall composition.

#### Supplementary Table S11. Associations between regional antibiotic dispensing and matching resistance-class ARG abundance.

| Antibiotic class | $\beta$ ($\log_{10}$ CPM) | 95% CI | *p*-value | *q*-value | Model $R^2$ |
| --- | --- | --- | --- | --- | --- |
| Beta-lactams | 0.072 | −0.012 to 0.156 | 0.0792 | 0.1981 | 0.270 |
| Fluoroquinolones | −0.937 | −5.567 to 3.694 | 0.5751 | 0.5929 | 0.140 |
| MLS | −0.266 | −1.629 to 1.096 | 0.5929 | 0.5929 | 0.065 |
| Sulfonamides/trimethoprim | −1.190 | −2.449 to 0.068 | 0.0586 | 0.1981 | 0.333 |
| Tetracyclines | −0.126 | −0.677 to 0.425 | 0.5723 | 0.5929 | 0.043 |

Models adjusted for $\log_{10}$ sequencing depth (16 WWTPs; 12 regions). $\beta$ represents change in $\log_{10}$ CPM per additional monthly dispensation per 1,000 inhabitants, averaged over February–April 2024. Inference used region-clustered CR2 standard errors and Satterthwaite degrees of freedom; FDR *q*-values are corrected across the five tests. Model $R^2$ includes both predictors.
